# Protocol for the development of sex specific population attributable risks for all-cause dementia

**DOI:** 10.64898/2026.12.20.26371073

**Authors:** Kaarin J. Anstey, Ying Xu, Md Hamidul Huque, Christina Dintica, Brooke Brady, Ruiye Chen, Meiwei Li, Weisi Chen, Kristine Yaffe

## Abstract

**Introduction:** The prevalence of all-cause dementia is over 40% higher in women than men, and women have higher incidence of Alzheimer’s disease possibly due to difference in risk burden(1). Despite this disparity, estimates of risk burden for dementia risk factors have typically combined data from men and women into single risk and prevalence estimates. We aim to evaluate the sex specific burden of dementia risk factors and develop sex specific population attributable risk (PAR) models for men and women for common risk factors, as well as a PAR model for women that also includes female reproductive health factors.

**Methods and analysis:** Risk factors will be selected for inclusion based on international guidelines and reports, and recent high-quality reviews (for reproductive variables). We will conduct an umbrella review to obtain the risk estimates and prevalence estimates for inclusion in the PAR Model. If the umbrella review does not yield the estimates, we will obtain them from primary studies identified in the umbrella review, a pre-registered de novo review following PRISMA guidelines or from analysis of primary studies. For analysis of primary studies to obtain risk estimates, we will apply a Fine and Gray subdistribution model within each cohort, adjusted for competing risk of death and relevant covariates, and pool estimates using random-effects meta-analysis where more than one estimate is available. We will use the Levin formula for estimating the unweighted population attributable risk for individual risk factors. For combined PAR we will use a multiplicative model.

**Strengths and limitations of this study:**

- This study will provide a comprehensive sex-specific estimation of population-attributable risk (PAR) for dementia and will include more risk factors than previous estimates.
- Strengths include the inclusion of female reproductive factors and prespecified sensitivity analyses.
- A limitation is the limited availability of data from low- and middle-income countries, which may limit the generalisability of the findings.
- Estimates of dementia cases potentially preventable through risk-factor modification are based on modelling assumptions and should not be interpreted as confirmed reductions in dementia incidence.

## INTRODUCTION

Alzheimer’s disease (AD) and Alzheimer’s disease related dementias (ADRD) are costly and highly prevalent conditions, accounting for approximately 60-80% of all dementia cases(2). With global population ageing, the number of people living with these conditions is projected to rise substantially worldwide. Although there is currently no effective cure for dementia, robust epidemiological evidence indicates that several modifiable risk factors are strongly associated with disease risk(3, 4). This suggests that eliminating, or even partially reducing, these exposures could meaningfully reduce incident AD/ADRD(4). Even modest delays in symptom onset could yield substantial public health benefits. For example, delaying onset by two years has been projected to result in two million fewer prevalent cases in the United States by 2050(5). Globally, a two-year delay could translate into 18.5 to 22.8 million fewer cases, while a one-year delay could prevent an estimated 9.2 to 11.8 million cases. These projections underscore the importance of risk reduction strategies at population level.

The importance of modifiable risk factors for estimating the potential benefits of dementia risk reduction was first identified in 2011(4). That approach has been adopted by the Lancet Standing Commission on Dementia with the 2024 Lancet Commission, estimating that up to 45 percent of dementia cases may be attributable to potentially modifiable exposures(6). The Commission identified 14 candidate risk factors, including low education; cardiovascular risk factors such as hypertension, elevated low density lipoprotein cholesterol, obesity, and diabetes; current smoking; physical inactivity; social isolation; depression; hearing loss; visual loss; excessive alcohol consumption; air pollution; and traumatic brain injury. However, the report did not explicitly account for sex specific differences in risk factor prevalence or effect estimates, nor did it incorporate important neuroendocrine and reproductive factors.

Sex differences are present in both the prevalence and incidence of AD/ADRD (2, 7). The prevalence of all-cause dementia is over 40% higher in women than men, and women have higher incidence of AD(1). Despite this disparity, approaches to risk reduction have typically combined data from men and women into single risk and prevalence estimates. Progress in reducing dementia risk among women has been limited by the absence of female-specific risk indices that incorporate established lifestyle, vascular, and environmental exposures, as well as the limited investigation of reproductive factors as predictors of incident disease. Moreover, population-level estimates of preventable risk rarely account for women’s reproductive health(8). Despite that, the associations between women’s reproductive factors and dementia have been recognized for over two decades (9).

In order to address the sex disparity in dementia incidence, we urgently need to obtain sex specific estimates of dementia risk burden so that appropriate preventive health policies and interventions can be developed. A key metric of population-level burden is the population attributable risk (PAR), which combines the relative risk and prevalence of a risk factor to estimate the overall number of cases that can be attributed to a risk factor or group of risk factors (4). The PAR has become an important single metric to describe complex risk phenomena and is now understood widely by policymakers and the public. In this study, we aim to estimate sex-specific PAR for dementia which has three components.

Therefore, our project has three parts to obtain these components. Part 1 involves obtaining sex specific risk estimates for each risk factor to be included in the PAR estimation. Part 2 involves obtaining sex specific prevalence of each risk factor to be included in PAR estimates. Part 3 describes the PAR methodology that will be used to estimate the PAR for men and women.

## METHODS AND ANALYSIS

### Part 1. Obtaining the risk estimates for dementia risk factors for men and women for inclusion in the PAR estimations

#### Determining which risk factors to include

Risk factors will be identified for inclusion in the PAR from review of the Lancet Commission Report and the World Health Organisation (WHO) 2026 Guidelines on risk reduction for Cognitive Decline and Dementia(10) as well as recent systematic reviews of female reproductive health factors that are associated with incident cognitive impairment and dementia risk. To enable direct comparison with the 2024 Lancet Commission report, we will include the 14 risk factors included in that report’s PAR estimation: low education, hearing loss, traumatic brain injury, hypertension, excessive alcohol consumption, obesity, current smoking, depression, physical inactivity, diabetes, social isolation, air pollution, high LDL cholesterol, and visual loss. In addition, we aim to evaluate two risk factors for inclusion that were discussed in the Lancet Commission Report, but at that time the Commission did not consider evidence sufficient to include, namely sleep problems and diet. These risk factors were recognized by the 2026 WHO Risk Reduction Guidelines for Cognitive Decline and Dementia. Finally, low socio-economic status was discussed by the Lancet Commission report and WHO as a risk factor for dementia but was not included in neither due to insufficient evidence. This will be considered for our review and included if there is sufficient evidence on sex specific effects. We consider this important because of the concern of neglect of social determinants of health noted in the wider literature, as well as emerging evidence and systematic reviews on this topic(11). We will identify women’s reproductive health factors from existing systematic review evidence (e.g.(12)) and are also guided by the common risk factor list for investigation developed by the Wellcome Trust CARE collaboration.

Several risk factors for dementia have different effects on late-life dementia risk depending on whether they occur in midlife or late life(13–16). We define midlife as 40 to 64 years, and late-life as 65 years and older. Where data allow, we will identify risk estimates mid life and late-life separately. We aim to obtain sex specific risk of dementia for women and men for the common risk factors.

#### Obtaining risk ratios using a hierarchical approach

We aim to obtain pooled estimates where possible and then use primary data sources (16). Pooling overcomes the limitations of low statistical power for low prevalence risk factors. The pooled estimates will be interpreted alongside their confidence intervals (CIs) and study quality ratings.

The first attempt to obtain risk estimates will be an umbrella review (a review of systematic reviews and meta-analyses). If this is not successful, we will then evaluate whether a pooled estimate of sex specific RRs can be calculated from primary studies in the most relevant recent systematic review identified in the umbrella review. If that is considered likely, we will proceed. If it is considered unlikely, a de novo review will be conducted. Also, if we do undertake a review of primary studies from the most recent review identified in the umbrella review but that does not yield the sex specific estimates, we will conduct a de novo review. If the de novo review does not yield sex specific estimates, we will estimate them from primary data sources. Details of these approaches are as follows:

#### Umbrella review

We will first review published meta-analyses of longitudinal population-, registry-, or community-based cohort studies published from 2015, in any language of all the non-reproductive risk factors individually, and then the reproductive risk factors as a group (Supplementary Table S1). The systematic review and meta-analysis will have the specified risk factor(s) as a primary focus and report sex-specific risk estimates for the risk factor(s). Eligible outcomes will include all-cause dementia, AD, and/or mild cognitive impairment defined according to research diagnostic criteria. Articles published in languages other than English will be included. We will exclude cross-sectional studies; studies that are not meta-analyses; and reviews that do not report sex-specific risk estimates for the relevant risk factors. This approach will be used except where the research team has a current systematic review that is suitable and in submission to a journal.

##### Search strategy

We will search four electronic databases including PubMed, Embase, PsycINFO, and the Cochrane Library. The general format of the searches will be: MeSH terms [dementia OR Alzheimer Disease], keywords and Boolean operators of ‘OR’ and ‘AND’. Search terms will be developed in consultation with a librarian. Backward chaining will be conducted by reviewing the reference lists of included systematic reviews and meta-analyses to identify any additional relevant studies. The full database-specific search strategies are provided in Supplementary Table S2.

##### Umbrella review Screening and selection

Database search results will be imported into Covidence (Veritas Health Innovation, Melbourne, Vic, Australia) and duplicates removed. Titles, abstracts and full texts will be screened by one reviewer. Any uncertainties regarding inclusion will be discussed with the full review team until consensus is reached. Reasons for exclusion will be recorded.

##### Data extraction

Data extraction will be conducted independently by two reviewers with any disagreements resolved by consensus. For each included review, the following information will be extracted: first author, publication year, risk factor reviewed, number of dementia cases in the exposed group in women and men, number of dementia cases in women and men, population characteristics (age of sample, sex, gender—where reported, country/region), female-specific and/or male-specific main risk estimates of Relative Risk (RR), Odds Ratio (OR), and/or Hazard Ratio (HR) with 95% CIs.

##### Quality assessment

Risk of bias (quality) assessment for each systematic review meeting study criteria will be conducted by two reviewers independently using the AMSTAR-2 tool(17) or the Joanna Briggs Institute quality rating tool(18). Risk of bias assessment for each primary study meeting study criteria will be conducted by two reviewers independently using the Newcastle-Ottawa Scale (NOS)(19). Discrepancies will be resolved through discussion with a third reviewer.

##### Data synthesis

Where more than one systematic review is identified that reports sex-specific estimates for a risk factor, we will select the risk ratio for inclusion considering recency of publication, number of studies included, quality of the systematic review, the length of follow-up of included studies, and whether it comprehensively reports data for midlife separately from late-life. We will summarise the evidence for each risk factor in a structured table and highlight any gaps in the evidence base.

##### Reporting

We will produce a summary document organised by risk factor domain and align reporting with PRISMA guidelines. A PRISMA flow chart will be produced from Covidence for each risk factor. Final sex specific risk estimates will be collated for use in the PAR estimation.

#### Re-analysis of primary studies from a systematic review

Where no systematic review reporting sex specific risk estimates for risk factors is identified, we will evaluate the most recent and comprehensive systematic review identified (no earlier than 2015) and determine whether it may be possible that the primary studies within that review may be re-analysed to obtain the pooled sex specific estimates. The systematic reviews will be assessed for the need to update, to include data from primary studies published in 2000 or later. If a review of promising studies is identified, the primary studies will be obtained, their data extracted by two reviewers, and pooled risk estimates will be calculated in R/Stata (version number will be updated at the time of analysis/reporting) using random-effects models to account for between-study heterogeneity. Results will be presented as pooled risk estimates with 95% CIs.

#### De novo review

If 1.2.2 and 1.2.3 do not identify sex specific estimates from suitable studies, we will conduct a de novo systematic review and meta-analysis to pool risk estimates reported in peer-reviewed longitudinal population or registry-based cohort studies published in 2000 or later, in any language. For each de novo systematic review, we will develop a protocol and pre-register that in PROSPERO. We will use search terms consistent with the umbrella review. Data will be managed in Covidence and reviews will follow the PRISMA guidelines(20).

#### Analysis of primary datasets to obtain sex specific estimates

If the above steps do not yield sex specific estimates suitable for inclusion in PAR analyses, we will estimate the effects from high-quality primary studies that include the relevant variables. Studies will be identified from the team’s expert knowledge of datasets and publications reporting on the key variables of interest (e.g. UK Biobank). We will prioritise datasets with large sample sizes and sufficient follow-up, as well as sufficient cases of incident dementia to allow for reliable estimates. (See supplementary Tables 3-5 for potential data sources and harmonisation checklist, and coding). Where needed, a random-effects meta-analysis will be conducted to estimate the pooled associations. Forest plots will be used to present the dataset specific and pooled effect estimates and to assess heterogeneity across datasets.

##### Inclusion/exclusion criteria

i. Only studies with diagnosis using standard validated diagnostic methods including the Diagnostic and Statistical Manual of Mental Disorders criteria (DSM-III-R, IV) or other well-established criteria that included the Mental State − Automated Geriatric Examination for Computer Assisted Taxonomy (GMS-AGECAT), criteria of National Institute of Neurological and Communicative Disorders of dementia and/or Alzheimer’s disease dementia will be considered.
ii. Participants with prevalent dementia will be excluded from analysis.

##### Statistical analysis and missing data

We will apply a Fine and Gray sub-distribution risk model to examine the association between each risk factor and incident dementia within each cohort adjusted for competing risk of death. Sex stratified models will be fitted. To avoid overestimating attributable burden over long follow-up periods, sex-specific sHRs will be transformed into cumulative incidence ratios using baseline unexposed cumulative incidence(21). Where cohort specific regression coefficients are available from more than one study, they will be pooled using a random effects meta-analysis. Multivariate normal multiple imputation will be used to address missing data in risk factors under the assumption that data are missing at random, whereby the probability of missingness can be explained by observed variables included in the imputation model(22). Each of the model will include age, education, corresponding risk factors and any potential covariates associated with missingness to make the imputation model congenial (23).

Ten imputed datasets will be generated. Regression coefficients estimated from each imputed dataset will then be combined using Rubin’s rules to obtain overall pooled estimates and standard errors.

#### Sex differences in risk estimates obtained from all methods

To formally assess sex differences in risk estimates, we will calculate the women-to-men Ratio of Odds Ratios, Ratio of Risk Ratios or Ratio of Hazard Ratios for dementia associated with each risk factor(24). To minimize heterogeneity arising from variations in study populations, exposure and outcome definitions and ascertainment methods, and study design, analyses will be restricted to primary studies that reported risk estimates for both women and men. In addition, sub-group analysis will be conducted by sex using the pooled risk estimates applied in the population attributable risk (PAR) calculations.

### Part 2. Obtaining the prevalence estimates for use in PAR analyses

We aim to obtain the sex-specific prevalence among women and men in midlife and late life of shared dementia risk factors including low education, hearing loss, traumatic brain injury, hypertension, excessive alcohol consumption, obesity, current smoking, depression, physical inactivity, diabetes, social isolation, air pollution, high LDL cholesterol, visual loss, poor diet, sleep problems, and low socioeconomic status, and the prevalence among women of reproductive health factors identified through Part 1. We will focus on high-income countries because a preliminary search of global sources showed that sex- and life-stage-specific prevalence estimates for most risk factors were rarely available. High-income countries also have more consistent data sources, allowing estimates to be compared across risk factors.

#### Shared dementia risk factors: hierarchical search and selection

The process of data selection for shared dementia risk factors is shown in Figure 1A. We will conduct a systematic evidence synthesis to estimate the sex- and life-stage-specific prevalence of common modifiable dementia risk factors in high-income countries. MEDLINE/PubMed, Google Scholar, the repositories of international health organisations (including WHO, the Global Burden of Disease Study, the NCD Risk Factor Collaboration and the International Diabetes Federation) and national statistical databases will be searched. For each candidate source, we will record sex- and life-stage-specific prevalence estimates and their uncertainty, the exposure definition, the year, and the data source with full reference. The prevalence of each risk factor (defined in Part 1) will be selected from those sources based on three criteria: the estimate is representative of the target population, it uses the same exposure definition as the corresponding risk estimate, and it is available by sex and for midlife and late-life. Candidate sources are classified into four tiers that will be worked through consecutively in order of preference: i) data hosted by international health agencies such as WHO, ii) pooled estimates from systematic reviews and meta-analyses, iii) nationally representative health surveys, iv) sub-national samples, regional surveys or datasets published more than 15 years ago. We will assess whether estimates are reported separately for women and men and for midlife and late-life. Where a higher-tier source reports only combined estimates, we will search lower tiers for stratified data.

**Figure 1.**
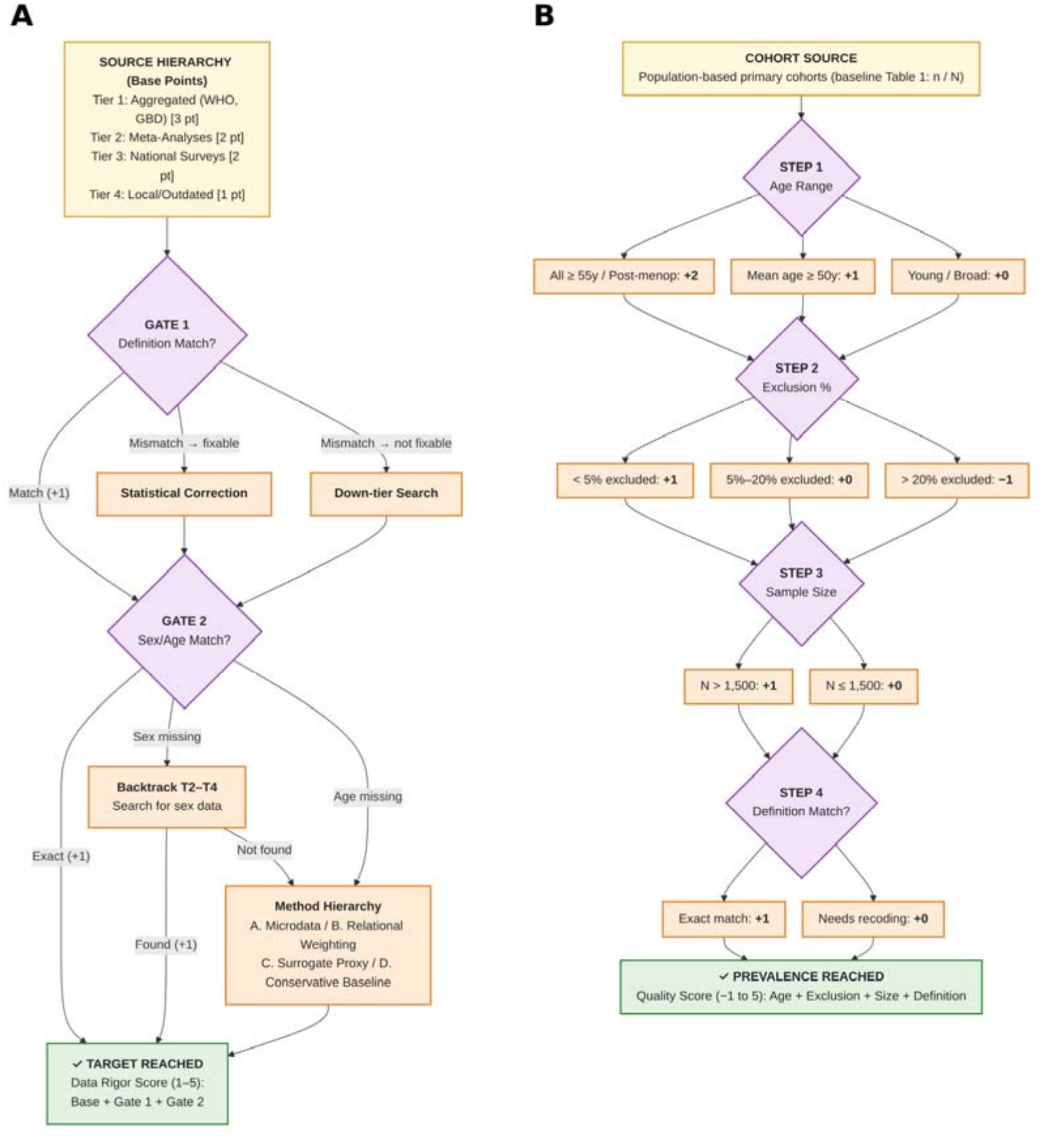
Workflow for selecting and scoring prevalence data sources for shared dementia risk factors (A) and female reproductive risk factors (B). Abbreviations: WHO, World Health Organization; GBD, Global Burden of Disease; Post-menop, postmenopausal; T2–T4, Tiers 2–4.

Where no stratified estimates are available, primary analysis of nationally representative data will first be applied and then several other strategies will be considered, such as application of age-pattern or sex-pattern ratios from reference cohorts to unstratified totals or using an estimate that is not sex- or life-stage-specific. We will score the quality of the data according to tiers and definition and demographic alignment, i.e. Tier 1 (3 points), Tiers 2 and 3 (2 points), Tier 4 (1 point), Definition concordance (1 point), stratification precision for age group and sex (1 point). One reviewer will conduct the source selection and data extraction, and a second reviewer will check these for consistency. Any discrepancies will be resolved by discussion.

Sex differences will be estimated as the absolute difference in prevalence (women minus men), separately for midlife and late life. Standard errors will be derived from the 95% CIs of each sex-specific estimate. P-values will be adjusted for multiple comparisons using the Benjamini–Hochberg false discovery rate procedure, with an adjusted p-value below 0.05 considered statistically significant. Risk factors without a reported measure of uncertainty will be described but not formally tested.

#### Female reproductive risk factors: primary cohort extraction and meta-analysis

A preliminary search showed that population prevalence of reproductive history is rarely reported using the sources used for shared risk factors. We will therefore derive prevalence estimates from primary population-based cohort studies. We will first evaluate articles identified in the umbrella search in Part 1 to identify the reference exposure definitions, or cut-offs, used in the risk estimates, and then screen the primary studies cited in these reviews. Only population- or community-based cohort studies will proceed to data extraction. For each eligible cohort, we will extract the number of women with the exposure (n), the analytic sample size (N), the country, the exposure definition, the mean age and/or age range, and the number of participants excluded, and calculate prevalence as n/N. Because reproductive history is largely fixed after menopause, we will not stratify by mid/late life. Instead, the target estimate is the prevalence of each exposure among women aged 55 years and older, by which age most reproductive events will have occurred.

Since several primary cohorts are expected to be available for most reproductive factors, we aim to pool them in a meta-analysis. Because these cohorts were designed to study dementia rather than to estimate prevalence, their samples may differ from the target population by excluding participants with baseline dementia or missing data. Each cohort will receive a quality score (Fig. 1B): i) age alignment will contribute 2 points for cohorts in which all participants are aged 55 years or older or are confirmed postmenopausal, and 1 point for cohorts with a mean age of 50 years or older; ii) selection bias will contribute 1 point if less than 5% of participants were excluded and 0 points for 5–20%, iii) a one-point penalty will be applied where more than 20% were excluded following conventional thresholds for missing data described in the Cochrane Handbook (25); iii) sample size will add 1 point for study sample size of more than 1,500 women based on the largest sample size recommended for prevalence studies by Naing et al (26); iv) definition concordance will add 1 point and no point for unmatched definitions. One reviewer will conduct the study screening, data extraction and quality scoring, and a second reviewer will check the data and score each cohort, with any discrepancies resolved by discussion. Estimates will be pooled using random-effects and heterogeneity will be quantified using the I² statistic. Where only one eligible cohort is available, its prevalence and 95% CI will be reported. The pooled prevalence of each reproductive factor will be reported with its 95%CI, the number of contributing cohorts and the I² statistic.

### Part 3. Population attributable risk estimation

We aim to estimate the PAR first for models that include the same risk factors as included in the Lancet 2024 Commission report, separately for women and men. In addition, we will estimate a PAR for women and men that includes the Lancet risk factors, plus sleep, unhealthy diet and low SES. Third, we will estimate a female-specific PAR that includes the 17 non-reproductive risk factors, as well as the reproductive risk factors identified in Stage 1. We will also calculate PAR separately for midlife and late life risk factors where risk estimate data are available across life-stages.

#### Statistical methods

##### Population Attributable Risk (PAR)

*p_l_R_l_p_cl_R_l_PAR_j_* The Lancet Commission 2024 report utilized the communality adjusted approach proposed by Norton et al. (2014)(27) for calculating combined PAR of 14 dementia risk factors. This method weights the individual PARs before combining them.

Mathematically this was summarized as

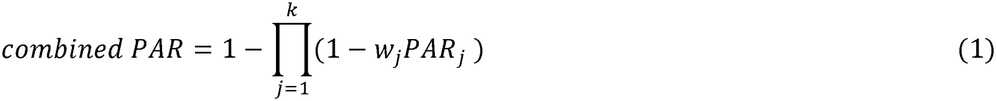

where *w_j_* = *i* − *communality_j_*, is a weight applied to the individual PAR for risk factor j, often estimated using principal component analysis. Recent analysis of PAR methods suggests that the communality adjusted PAR often results significant underestimation of the PAR(28).

An alternative formulation the PAR has been provided by Welberry et al. (28) where the exact relationship between variables in a dataset has been modelled when estimating the prevalence component of the PAR but still relies on the assumption of risk ratios free from confounding and effect modification. Bruzzi et al (1985)(29) also provide an alternative formulation of combined PAR using prevalence among cases (similar to Miettinen et al.’s approach (30)). This approach can be calculated using individual level and summary data from participating cohorts and can provide unbiased estimates in presence of confounding and effect modification. However, calculating this approach requires the prevalence of exposure among cases which are rarely observed in the literature.

Therefore, due to unavailability of prevalence of exposure among cases, the primary approach will be to use the unweighted Levin formulation for combined PAR, whereby individual PARs for binary and categorical risk factors will be calculated using the appropriate Levin formulation and combined using equation (1), with all weights set to 1. Despite potential bias, this pragmatic approach enables the estimation of PAR using summary level population prevalence estimates that are readily available from the country specific surveys. In cases when the prevalence of the relevant exposure is available, we will also conduct two sensitivity analyses of PAR methods based on methods requiring prevalence of exposure among cases. They are:

a. **Unweighted Miettinen-based combined PAR** (**30**): We will calculate individual PARs for binary and categorical risk factors using the appropriate Miettinen PAR formulation and combine them using equation (1), with all weights set to 1.
b. **Bruzzi multiplicative:** Bruzzi et al. (1985) obtained joint PAR using the distribution of exposure patterns among cases by cross-classifying K-categorical risk factors into J mutual exclusive strata (29). We assume multiplicative relative risk of main effect without interaction in obtaining relative risk of each joint exposure pattern(28). We will combine confounder-adjusted main-effect risk ratios (RRs) from meta-analyses with the distribution of joint exposure patterns among incident dementia cases in the cohort. For each pattern, we will multiply the RRs for the exposures present to obtain the joint RR, assuming no interaction on the RR scale. We will then multiply attributable risk 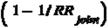 associated with each pattern by the proportion of dementia cases in corresponding pattern and sum across patterns. The next section outlines the detailed approach for estimating prevalence of exposure among cases.

##### Prevalence of exposure among cases

In addition to population-level risk factor prevalences, we will explore the feasibility of obtaining exposure prevalences among dementia cases from the same sources used to derive relative risk estimates. Specifically, where relative risks are obtained from systematic reviews and meta-analyses, we will investigate whether exposure prevalences among dementia cases can be extracted from the studies included in these reviews. However, as such information is rarely reported, we will also explore the feasibility of using the case mix of existing large longitudinal cohorts, such as UK Biobank and ARIC, to estimate exposure prevalences among dementia cases.

## Discussion

To our knowledge, this will be the first thorough sex-specific estimation of PAR for dementia, and it will include more risk factors than prior estimates. Other strengths include the inclusion of female reproductive factors, and the sensitivity analyses. We expect a limitation to be the lack of data from low- and middle-income countries. We also acknowledge that the study focusses on all-cause dementia and this is primarily comprised of cases of AD. Further work is needed to validate models for vascular dementia and other dementia subtypes. Our study focusses on midlife and late-life and once data become available, exposures during early adulthood and childhood may be considered important for inclusion in PAR models. Finally, we acknowledge that the PAR is an aggregated estimate that depends on the quality of measures in the primary data. The inference of dementia cases that can be averted due to risk mitigation is also unproven.

## Ethics and dissemination

Ethics approval is provided by the University of New South Wales Human Research Ethics Committee (UNSW iRECS10281) and the University of Southern California IRB1884743. Results of the study will be published in peer reviewed articles, including full records of primary data sources and reviews that provide information for the final models.

## Supplementary materials

**Table S1** Search strategies for reproductive risk factors

**Table S2** Search strategies for umbrella review

**Table S3** Potential data sources identified for the study

**Table S4** Availability of variables in each dataset

**Table S5** Variable definition and coding scheme

## Author’s contribution

All authors contributed to critically revising and drafting the protocol and approved the final draft. KJA developed the first draft of the manuscript, obtained funding and oversaw the project. KY obtained funding and oversaw the project. ML developed the search strategy for the umbrella review with input from all authors. AC developed the methodology for prevalence with input from authors. HH developed the analysis plan for Part 3 in consultation with the other authors. YX and HH developed methods for estimating sex differences.

## Data Availability Statement

All data produced in the present study are available upon reasonable request to the authors

