## Supplementary material for "Protocol for the development of sex specific population attributable risks for all-cause dementia"

**Supplementary materials**

**Contents:**

**Table S1** Search strategies for reproductive risk factors

**Table S2** Search strategies for umbrella review

**Table S3** Potential data sources identified for the study

**Table S4** Availability of variables in each dataset

**Table S5** Variable definition and coding scheme

| **Risk factors** | **Proposed search terms (use PubMed as example)** |
| --- | --- |
| Number of pregnancies (Parity) | Parity[Mesh] OR Gravidity[Mesh] OR parity[tiab] OR nulliparit*[tiab] OR primiparit*[tiab] OR multiparit*[tiab] OR "number of pregnancies"[tiab] OR "pregnancy number"[tiab] OR gravidity[tiab]  OR gravida*[tiab] OR nulligravida[tiab] OR multigravida[tiab] OR primigravida[tiab] |
| Bilateral oophorectomy | Ovariectomy[Mesh] OR ovariectom*[tiab] OR oophorectom*[tiab] |
| Hysterectomy | Hysterectomy[Mesh] OR Hysterectom*[tiab] |
| Reproductive period (including age at menarche and age at menopause) | (1) terms related to **menarche**: Menarche [Mesh] OR puberty [Mesh] OR sexual maturation [Mesh] OR “age at menarche” [tiab] OR menarch*[tiab] OR pubert*[tiab] OR “sexual maturation”[tiab] OR precocious[tiab]  (2) terms related to **menopause**: Menopause[Mesh] OR Climacteric[Mesh] OR Perimenopause[Mesh] OR Postmenopause[Mesh] OR "age at menopause"[tiab] OR menopaus*[tiab] OR climacteric[tiab] OR perimenopaus*[tiab] OR postmenopaus*[tiab] OR "onset menopause"[tiab] OR "age at natural menopause"[tiab] OR "final menstrual period"[tiab] OR "final menstruation"[tiab]  (3) terms related to **reproductive period**: "reproductive timing"[tiab] OR "reproductive time"[tiab] OR "reproductive duration"[tiab] OR "reproductive year*"[tiab] OR "reproductive history"[tiab] OR "reproductive span*"[tiab] OR "reproductive life span*"[tiab] OR "reproductive period"[tiab] |
| Menopause Hormone therapy (MHT) | Hormone Replacement Therapy[Mesh] OR Estrogen Replacement Therapy[Mesh] OR Estrogens[Mesh] OR Progestins[Mesh] OR "hormone replfemale-specificacement therapy"[tiab] OR "hormone therapy"[tiab] OR HRT[tiab] OR HT[tiab] OR MHT[tiab] OR "estrogen therapy"[tiab] OR "estrogen replacement therapy"[tiab] OR ERT[tiab] OR oestrogen[tiab] OR "oestrogen therapy"[tiab] OR "oestrogen replacement therapy"[tiab] OR estradiol[tiab] OR "estradiol therapy"[tiab] OR "estrogen-progest* therapy"[tiab] OR "estrogen and progest* therapy"[tiab] OR "postmenopausal hormone therapy"[tiab] OR "post-menopausal estrogens"[tiab] OR "postmenopausal estrogens"[tiab] OR "reproductive hormones"[tiab] OR "non-contraceptive hormones"[tiab] OR "non-contraceptive estrogens"[tiab] |
| Pregnancy complications | "Pregnancy Complications"[Mesh] OR "Pregnancy/complications"[Mesh] OR "Pregnancy/pathology"[Mesh] OR "Pregnancy/physiopathology"[Mesh] OR "Pregnancy Outcome/complications"[Mesh] OR "Pregnancy Outcome/pathology"[Mesh] OR "Pregnancy Outcome/physiopathology"[Mesh] OR "pregnancy complication*"[tiab] OR "adverse birth outcome*"[tiab] OR "adverse pregnancy outcome*"[tiab] OR "gestational hypertension"[tiab] OR GH[tiab] OR "gestational diabetes mellitus"[tiab] OR "gestational diabetes"[tiab] OR GDM[tiab] OR HDP[tiab] OR "hypertensive disorders of pregnancy"[tiab] OR “preeclampsia” OR “pre-eclampsia” OR “Preterm Labor” OR “Still birth” OR “miscarriage” or “pregnancy loss” |
| Hormonal contraceptive use | PubMed: "Contraceptives, Oral"[Mesh] OR "Contraceptive Agents"[Mesh] OR "Hormonal Contraception"[Mesh] OR "oral contraceptives"[tiab] OR "contraceptive agents"[tiab] OR "birth control pill"[tiab] OR "hormonal contraception"[tiab] |

**Table S1** Search strategies for reproductive risk factors

**Table S2** Search strategies for umbrella review

The searches combined terms for systematic reviews or meta-analyses, dementia-related outcomes, the relevant risk factor and risk estimates. Search strategies were adapted to the indexing terms and syntax of each database. The full search strategy for cholesterol is provided below as an example.

| **Database and platform** | **Search strategy** |
| --- | --- |
| **Embase & PsycINFO (Ovid)** | **Review terms:** (systemati* OR meta-analys*).ti,ab.  **Outcome terms:** (exp dementia/ OR exp Alzheimer disease/ OR dementia.ti,ab. OR "cognitive impairment".ti,ab. OR alzheimer*.ti,ab.)  **Exposure terms:** (exp cholesterol/ OR exp lipids/ OR cholesterol.ti,ab. OR "total cholesterol".ti,ab. OR HDL.ti,ab. OR "high density lipoprotein".ti,ab. OR LDL.ti,ab. OR "low density lipoprotein".ti,ab. OR "lipid profile".ti,ab. OR triglycerides.ti,ab. OR dyslipidemia.ti,ab. OR hypercholesterolemia.ti,ab.)  **Risk-estimate terms:** (risk.ti,ab. OR "risk of dementia".ti,ab. OR hazard.ti,ab. OR "hazard ratio".ti,ab. OR odds.ti,ab. OR "odds ratio".ti,ab.)  **Final combination:** 1 AND 2 AND 3 AND 4 |
| **PubMed** | **Review terms:** (systemati*[tiab] OR meta-analys*[tiab]) OR ("Meta-Analysis"[pt] OR "Systematic Review"[pt])  **Outcome terms:** (dementia[MeSH Terms] OR "Alzheimer Disease"[MeSH Terms] OR dementia[tiab] OR "cognitive impairment"[tiab] OR alzheimer*[tiab])  **Exposure terms:** ("Cholesterol"[MeSH] OR "Lipids"[MeSH] OR cholesterol[tiab] OR "total cholesterol"[tiab] OR HDL[tiab] OR "high density lipoprotein"[tiab] OR LDL[tiab] OR "low density lipoprotein"[tiab] OR "lipid profile"[tiab] OR triglycerides[tiab] OR dyslipidemia[tiab] OR hypercholesterolemia[tiab])  **Risk-estimate terms:** (risk[tiab] OR "risk of dementia"[tiab] OR hazard[tiab] OR "hazard ratio"[tiab] OR odds[tiab] OR "odds ratio"[tiab])  **Final combination:** 1 AND 2 AND 3 AND 4 |
| **Cochrane Library** | **Review terms:** (systemati* OR meta-analys*)  **Outcome terms:** (dementia OR "Alzheimer Disease" OR "cognitive impairment" OR alzheimer*)  **Exposure terms:** (cholesterol OR HDL OR "high density lipoprotein" OR LDL OR "low density lipoprotein" OR "lipid profile" OR triglycerides OR dyslipidemia OR hypercholesterolemia)  **Risk-estimate terms:** (risk OR "risk of dementia" OR hazard OR "hazard ratio" OR odds OR "odds ratio")  **Final combination:** 1 AND 2 AND 3 AND 4 |

**Table S3** Potential data sources identified for the study

| **Cohort** | **Location and design** | **Sample and age** | **Recruitment** | **Follow-up and outcome ascertainment** |
| --- | --- | --- | --- | --- |
| **UK Biobank** | Longitudinal population-based cohort | Morethan500,000 participants aged 40–69 years | Recruited across the UK between 2006 and 2010 | Approximately 14 years of follow-up through linked NHS electronic health records. Dementia diagnoses were identified from self-reported medical history, primary care records, hospital records and death registries using ICD-9 and ICD-10 codes. |
| **ARIC** | Population-based cohort conducted in four US communities | 15,792 participants aged 45–65 years at baseline | Probability-based sampling | Participants underwent clinical examinations, including two examinations three years apart, and annual follow-up interviews. Further details are reported elsewhere [20]. |
| **Cardiovascular Health Study (CHS)** | Population-based cohort conducted in four US communities | 5,888 adults aged ≥65 years | Participants were randomly recruited from Medicare eligibility lists using a two-stage sampling process. Sampling was designed to achieve an approximate 60:40 female-to-male ratio across age groups of 65–69, 70–74, 75–79 and ≥80 years | Follow-up included semi-annual contacts, alternating between telephone interviews and clinical assessments. Dementia follow-up ranged from approximately 5 to 7 years. Further details are reported elsewhere [21]. |
| **Framingham Heart Study (FHS)** | Longitudinal population-based cohort | Original cohort: 5,209 adults aged 30–62 years at recruitment. Offspring cohort: 5,104 men and women | The original cohort was recruited in 1948. The Offspring cohort, comprising biological offspring of original participants and their spouses, was recruited between 1971 and 1975 | Dementia-free participants in the original cohort were identified during examinations conducted between 1976 and 1978 (examination 15). Additional diagnostic assessments were conducted over subsequent follow-up periods. |
| **PATH Through Life Study** | Ongoing population-based Australian longitudinal cohort | Approximately 7,500 participants across three age groups: early life, 20–24 years (n=2,404); midlife, 40–44 years (n=2,530); and late life, 60–64 years (n=2,509) | Participants were recruited at baseline in 2001–2002 | MCI and dementia were diagnosed using criteria from the *Diagnostic and Statistical Manual of Mental Disorders*, Fourth Edition (DSM-IV). |

**Table S4**: Availability of variables in each dataset

| Variable | UK Biobank | ARIC | CHS | FHS | PATH |
| --- | --- | --- | --- | --- | --- |
| Age | Y | Y | Y | Y | Y |
| Sex | Y | Y | Y | Y | Y |
| Race/Ethnicity | Y | Y | Y | Y | Y |
| 1. Education | Y | Y | Y | Y | Y |
| 2. Midlife Obesity | Y | Y | -- | Y | Y |
| 3. Midlife Hypertension | Y | Y | Y | Y | Y |
| 4. Diabetes | Y | Y | Y | Y | Y |
| 5. Abnormal cholesterol |  |  |  |  |  |
| Hypercholesterolemia | Y | Y | Y | -- | -- |
| LDL cholesterol | Y | Y | Y | -- | -- |
| 6. Current smoking | Y | Y | Y | Y | Y |
| 7. Traumatic Brain Injury | Y | Y | Y | -- | Y |
| 8. Excessive alcohol intake | Y | Y | Y | Y | Y |
| 9. Physical inactivity | Y | Y | Y | Y | Y |
| 10. Depression (Yes vs No) | Y | Y | Y | Y | Y |
| 11. Hearing loss (Yes vs No) | Y | Y | Y | Y | Y |
| 12. Visual impairment (Yes vs No) | Y | Y | Y | -- | Y |
| 13. Social Isolation/loneliness |  |  |  |  |  |
| Social Isolation (Yes vs No) | Y | Y | Y | -- | -- |
| Loneliness (Yes vs No) | Y | -- | Y | -- | Y |
| 14. Unhealthy diet (Yes vs No) | Y | Y | Y | -- | Y |
| 15. Sleep problem |  | -- |  |  |  |
| Insomnia | Y | Y | Y | Y | Y |
| Sleep Breathing disorder | -- | Y | -- | Y | -- |
| 16. Air pollution | Y | -- | -- | -- | -- |
| 17. Gravidity | Y | Y | Y | Y | -- |
| 18. Parity | Y | Y | Y | Y | Y |
| 19. Age at menarche | Y | Y | -- | Y | Y |
| 20. Age at menopause | Y | Y | Y | Y | Y |
| 21. Type of menopause | Y | Y | -- | Y | Y |
| 22. Hormonal contraceptive | Y | Y | -- | Y | Y |
| 23. Short reproductive span | Y | Y | -- | Y | Y |
| 24. Ever use menopausal hormone therapy (MHT) | Y | Y | Y | Y | Y |
| 25. Hysterectomy | Y | Y | Y | Y | Y |
| 26. Oophorectomy | Y | Y | Y | Y | -- |
| 27. Pregnancy complications (pre-eclampsia) | Y | - | - | - | - |
| 28. Infertility (PCOS, Endometriosis, irregular menstrual cycles etc) | Y | - | - | - | - |
| 29. Estrogen only MHT | -- | Y | Y | -- | -- |
| 30. Estrogen/Progesterone MHT | -- | Y | Y | -- | -- |

**Table S5** Variable definition and coding scheme

| Variable | Description | Data type | Coding |
| --- | --- | --- | --- |
| Age | Age of the participants | Continuous |  |
| Sex | Biological sex assigned at birth | Binary | 1=Male  0=Female |
| Race/Ethnicity | Self-identified race and ethnicity | Binary | 1=Non-white  0=White |
| 1. Education (educat) | Less than high school certificate | Binary | 1= Less than high school certificate (0-11 years)  0= High school certificate and above (≥12 years) |
| 2. Midlife Obesity (obesity) | BMI ≥30 kg/m^2^ | Binary | 1=Yes, 0=No |
| 3. Midlife Hypertension | Systolic blood pressure ≥140 mmHg or diastolic blood pressure ≥90 mmHg or self-reported hypertension or taking BP medication | Binary | 1=Yes, 0=No |
| 4. Diabetes | Fasting plasma glucose ≥126 mg/dL or HbA1c ≥6.5% or two hours plasma glucose ≥200 mg/dL or random plasma glucose ≥200 mg/dL or medical record or clinical diagnosis | Binary | 1=Yes, 0=No |
| 5. Abnormal Cholesterol | Total cholesterol ≥200 mg/dL (equivalent to 5.2 mmol/L) or low-density lipoprotein (LDL) ≥130 mg/dL (equivalent to 3.4 mmol/L) or taking medications for high cholesterol | Binary | 1=Yes, 0=No |
| 6. Current smoking | Currently smoking | Binary | 1=Yes, 0=No |
| 7. Traumatic Brain Injury | Self-reported history of TBI with loss of consciousness or clinician-diagnosed TBI with loss of consciousness or medical record-documented TBI with loss of consciousness | Binary | 1=Yes, 0=No |
| 8. Excessive alcohol intake | ≥8 US standard drinks/week (equivalent to 112 g/ethanol/week) for women and ≥15 US standard drinks/week (equivalent to 210 g/ethanol/week) for men | Binary | 1=Yes, 0=No |
| 9. Physical inactivity | <150 minutes of moderate-intensity activity per week or less than 75 minutes of vigorous-intensity activity per week or not achieving an equivalent combination | Binary | 1=Yes, 0=No |
| 10. Depression (Yes vs No) | Meeting instrument-specific threshold or self-reported clinician diagnosis of depression or current treatment for depression | Binary | 1=Yes, 0=No |
| 11. Hearing loss (Yes vs No) | Pure-tone average (PTA) ≥20 dB HL in the better-hearing ear or self-reported hearing difficulty or current use of hearing aid | Binary | 1=Yes, 0=No |
| 12. Visual impairment (Yes vs No) | Visual acuity worse than 6/12 (20/40) in the better-seeing eye or self-reported difficulty seeing despite wearing glasses | Binary | 1=Yes, 0=No |
| 13. Social Isolation/loneliness |  |  |  |
| Social Isolation (Yes vs No) | Meeting instrument-specific threshold or reports low frequency of social contacts or lives alone (structural proxy) or meets dataset-defined composite classification | Binary | 1=Yes, 0=No |
| Loneliness (Yes vs No) | Subjective loneliness | Binary | 1=Yes, 0=No |
| 14. Unhealthy diet | Low adherence to a healthy dietary pattern: being in the lowest sex-specific quintile of either the MIND diet score or the alternate Mediterranean diet score (aMED) | Binary | 1=Yes, 0=No |
| 15. Sleep problem |  |  |  |
| Poor sleep quality | (Self-reported trouble falling asleep or waking up several times at night) and daytime tiredness; or a sleep questionnaire indicating significant sleep disturbance | Binary | 1=Yes, 0=No |
| Sleep-disordered breathing | Self-reported clinician diagnosis of sleep apnoea or current treatment for sleep apnoea | Binary | 1=Yes, 0=No |
| 16. Air pollution | Annual mean PM2.5 concentration (µg/m^3^) | Binary | 1=annual mean PM 2.5 concentration >10 µg/m3 for the residential location,  0=annual mean PM2.5 concentration ≤10 µg/m3 |
| 17. Gravidity | ≥1 lifetime pregnancy irrespective of outcome (ever vs never) | Binary | Ever=≥1 pregnancy,  Never=0 pregnancy |
| 18. Parity | Total number of live births | Categorical | Nullipara=0, Primipara=1, Multipara=2-4, Grand-multipara:≥5 |
| 19. Age at menarche | Age at first menstrual period (years) | Continuous, categorical | ≤11 years, 12-13 years, ≥14 years |
| 20. Age at menopause | Age at menopause (years) | Continuous, categorical | 45 years, 45-54 years, ≥55 years |
| 21. Type of menopause | Natural vs non-natural (any of surgery, chemotherapy, or radiotherapy) | Binary | 1=Non-natural,  0=Natural |
| 22. Hormonal contraceptive | Any use of hormonal contraceptives | Categorical | 1=Ever, 0=Never |
| 23. Short reproductive span | Age menopause minus age at menarche (years) | Binary | 1=<35 years,  0=≥35 years |
| 24. Ever use menopausal hormone therapy (MHT) | Any postmenopausal hormone therapy use | Binary | 1=Ever, 0=Never |
| 25. Hysterectomy | Surgical removal of uterus | Binary | 1=Ever,  0=Never |
| 26. Oophorectomy | Surgical removal of ovaries | Categorical | None, unilateral, bilateral |
| 27. Pregnancy complications (pre-eclampsia) |  | Binary | 1= Yes  0= No |
| 28. Infertility (PCOS, Endometriosis, irregular menstrual cycles etc) |  | Binary | 1= Yes  0= No |
| 29. Estrogen only MHT |  | Binary | 1= Yes  0= No |
| 30. Estrogen/Progesterone MHT |  | Binary | 1= Yes  0= No |
